# Joint care cascade for coexisting hypertension and diabetes among adults in Bangladesh: changes between 2017–18 and 2022 and socioeconomic inequalities

**DOI:** 10.64898/2026.12.14.26370401

**Authors:** Shirazum Munira, Md Sakawat Hossain

**Affiliations:** Department of Internal Medicine, BRB Hospitals Limited, Dhaka, Bangladesh; Department of Statistics, Noakhali Science and Technology University, Noakhali, Bangladesh

## Abstract

Hypertension and diabetes often occur in the same person, and both need good treatment. In Bangladesh, national studies have so far looked at the care cascade for each condition on its own. We used biomarker data on adults aged 18 years and older from the 2017–18 (n = 11,990) and 2022 (n = 13,254) Bangladesh Demographic and Health Surveys. Hypertension was defined as blood pressure of 140/90 mmHg or higher or use of antihypertensive medication, and diabetes as fasting plasma glucose of 7.0 mmol/L or higher or use of glucose-lowering medication. For adults with both, we estimated how many were aware of both conditions, treated for both and controlled for both, using survey-weighted methods, modified Poisson regression and Erreygers concentration indices. Coexisting hypertension and diabetes was present in 4.7% (95% confidence interval 4.2–5.2) of adults in 2017–18 and 5.5% (5.1–6.0) in 2022. In each survey, 37.3% of this group knew they had both conditions and 31–32% were being treated for both, but only 4.2% (2.7–6.2) and 2.9% (1.7–4.8) had both under control. With the diabetes-specific blood pressure target of below 130/80 mmHg, joint control was just 1.0% and 1.3%. In adults on treatment for both, blood pressure control rose from 31.6% to 44.1%, whereas glycaemic control fell from 35.0% to 20.7%. Pro-rich inequality grew for joint awareness (change in Erreygers index 0.162, 95% CI 0.029–0.294) and joint treatment (0.146, 0.022–0.267). Women, older adults, and those with more schooling or wealth were more likely to be aware of and treated for both conditions. Fewer than one in twenty Bangladeshi adults with both conditions have both controlled, and we saw no clear change between 2017–18 and 2022. Checking blood pressure and glucose at every health contact, and better glucose management in primary care, are needed.

## Introduction

Non-communicable diseases (NCDs) now account for about two-thirds of deaths in Bangladesh [1], and hypertension and diabetes are the most common of them. The 2022 Bangladesh Demographic and Health Survey (BDHS) found hypertension in roughly one adult in five and diabetes in roughly one in six [2,3]. Many of these adults do not know they are ill, and fewer still are well controlled. In 2022, only about one in five adults with hypertension had controlled blood pressure (BP) [2], and fewer than one in ten adults with diabetes had controlled glucose [4].

The two conditions often go together; about 4.5% of Bangladeshi adults had both in 2017–18 [5]. Having both sharply raises the risk of stroke, coronary heart disease, heart failure and chronic kidney disease, which is why guidelines advise a lower BP target of <130/80 mmHg for these patients [6]. Their care is also harder to deliver. They need regular follow-up, checks of both BP and glucose, and at least two types of medicine for life, and treatment falls short if either condition is missed or left uncontrolled.

Separate care cascades have been published for hypertension [2,7–9] and for diabetes [4,10] in Bangladesh. Studies that looked at the two conditions together have reported prevalence, associated factors and socioeconomic inequality [5,11,12], but not how people with both move through diagnosis, treatment and control. A recent study from rural Faridpur reported separate cascades and found both conditions in 10.6% of adults aged 30 years and older [13]. Separate cascades cannot tell us what happens to the patient who has both. Someone counted as controlled in the hypertension cascade may still have uncontrolled diabetes, and the reverse is also true. Joint cascades from India have shown wide gaps [14], but Bangladesh has no national estimate. Nor do we know whether things changed between 2017–18 and 2022, a period that covered the Multisectoral Action Plan for NCDs 2018–2025 [15] and the COVID-19 pandemic.

We used nationally representative biomarker data from BDHS 2017–18 and 2022 to: (i) estimate the prevalence of coexisting hypertension and diabetes among adults aged 18 and older; (ii) describe the joint cascade of awareness, treatment and control; (iii) assess change between the two surveys; (iv) measure socioeconomic inequality at each step and identify associated factors; and (v) estimate the share of treated patients who meet the diabetes-specific BP target.

## Materials and methods

### Study design and data source

We conducted a repeated cross-sectional secondary analysis of the 2017–18 and 2022 Bangladesh Demographic and Health Surveys (BDHS) [3,16] and reported the study according to the STROBE guideline [17]. Both surveys used a two-stage stratified cluster design. Enumeration areas were selected with probability proportional to size within sampling strata, and households were systematically selected within each sampled enumeration area. Approximately one-quarter of sampled households in 2017–18 and one-sixth in 2022 were selected for biomarker measurement. Adults aged 18 years or older in those households were eligible for blood pressure and fasting glucose testing. We obtained the data from the DHS Program with permission.

### Study population

We included adults aged 18 years or older in households selected for biomarker measurement. We excluded participants recorded as pregnant and those without valid blood pressure or glucose measurements. We then restricted the analysis to participants with a recorded fasting duration of at least 8 hours. We used the recorded fasting indicator in 2017–18 (SB334H) and the first-appointment fasting indicator in 2022 (SB263A for women and SB363A for men). The analytic sample comprised 11,990 adults in 2017–18 and 13,254 in 2022 (Fig 1; S1 Table).

**Fig 1.**
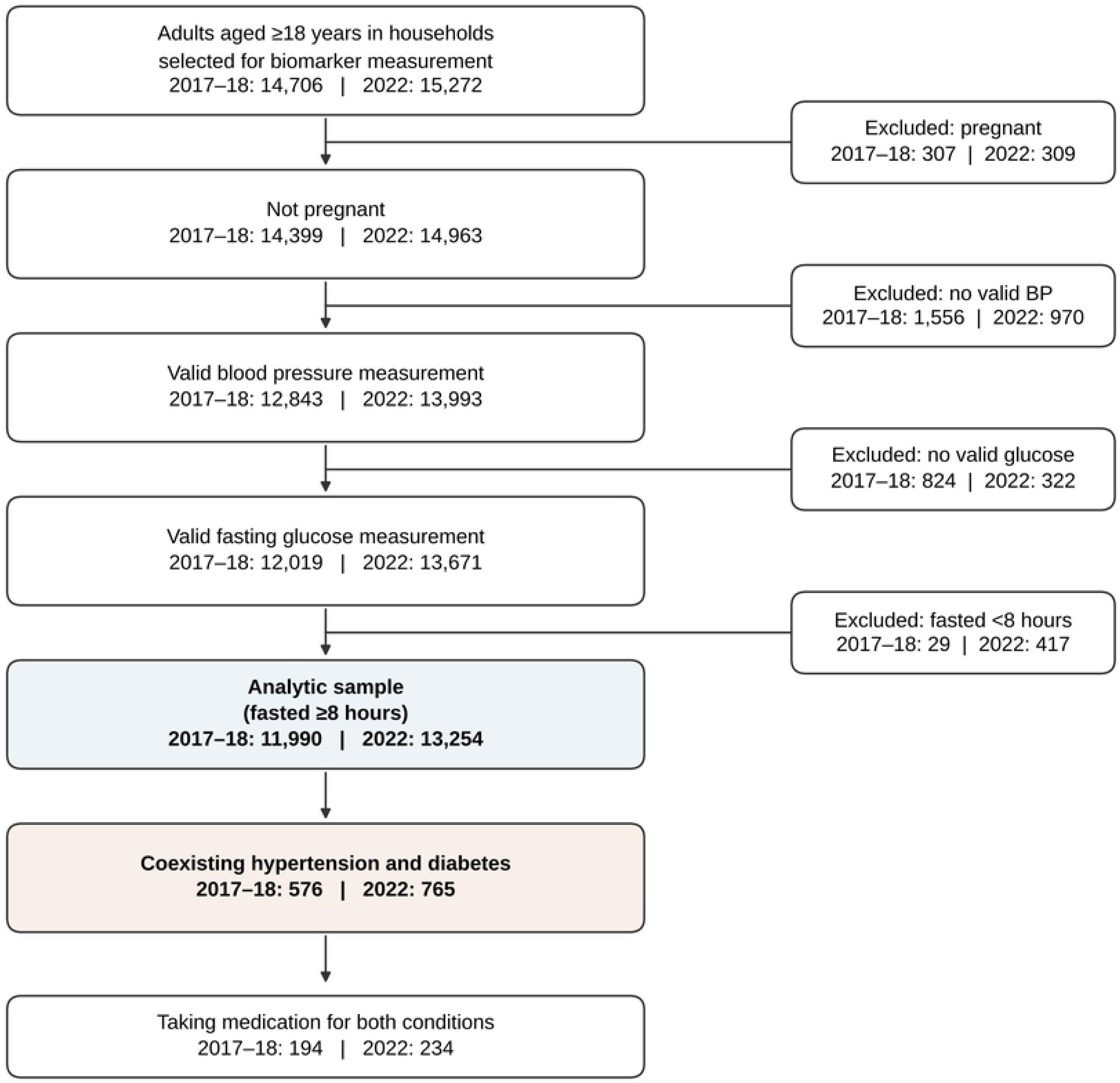
Flow of participants through the study. Selection of the analytic sample from the 2017–18 and 2022 Bangladesh Demographic and Health Surveys, showing the number excluded at each step, the number of adults with coexisting hypertension and diabetes and the number taking medication for both conditions. BP, blood pressure.

### Measurements

Trained health technicians measured BP three times at intervals of about 5 minutes during a single sitting, using automated digital monitors with a cuff sized to arm circumference (LIFE SOURCE UA-767 Plus in 2017–18 and UA-767F/FAC in 2022) [3,16]. We used the survey’s final BP value, the mean of the second and third readings [3,16]. Fasting glucose was measured in capillary whole blood with a HemoCue Glucose 201 RT analyser and converted to a plasma-equivalent value in mmol/L [3,16]. Respondents were asked whether a doctor or other health worker had ever told them they had high BP or diabetes, and whether they were currently taking prescribed medicine for each condition.

### Outcome definitions

Hypertension was defined as systolic BP ≥140 mmHg, diastolic BP ≥90 mmHg, or current use of antihypertensive medication [3,18]. Diabetes was defined as fasting plasma glucose (FPG) ≥7.0 mmol/L or current use of glucose-lowering medication [3,19]. Adults meeting both definitions were classed as having coexisting hypertension and diabetes. Among adults with both conditions, the cascade steps were: (1) aware of at least one condition; (2) aware of both, meaning previously diagnosed with both by a doctor or health worker; (3) treated for both, meaning currently taking medication for both; and (4) controlled for both, meaning treated for both, with BP <140/90 mmHg and FPG <7.0 mmol/L.

For the joint care cascade, each step used all adults with coexisting hypertension and diabetes as the denominator. We also evaluated joint control using a stricter blood pressure threshold of <130/80 mmHg [6]. In a separate analysis restricted to adults currently taking medication for both conditions, we estimated the proportions with blood pressure <140/90 mmHg, blood pressure <130/80 mmHg, and fasting plasma glucose <7.0 mmol/L. For each blood pressure threshold, we also estimated the proportion meeting both the blood pressure and glucose criteria.

### Covariates

Covariates were survey round, sex, age group (18–39, 40–59 and ≥60 years), urban or rural residence, education (none, primary, secondary and higher), household wealth quintile, body mass index (BMI) and administrative division. Education was obtained from the adult biomarker record in 2017–18 (SB306) and the household roster in 2022 (HV106). BMI was grouped as <18.5, 18.5 to <23.0, 23.0 to <27.5 and ≥27.5 kg/m².

### Statistical analysis

We used the DHS household sample weight (HV005), primary sampling unit identifier (HV021) and sampling-error stratum (HV022). Survey strata were distinguished by survey round. Table 1 presents survey-weighted percentages and unweighted counts for adults with coexisting hypertension and diabetes. BMI percentages were calculated among participants with valid BMI. We used Taylor linearisation to estimate standard errors for proportions and calculated 95% confidence intervals (CIs) on the logit scale. We compared proportions between rounds using z-tests for independent survey estimates.

**Table 1.** Characteristics of adults with coexisting hypertension and diabetes (weighted %, unweighted n).

| Characteristic | 2017–18 (n = 576) | 2022 (n = 765) |
|---|---|---|
| Age 18–39 years | 20.6 (122) | 16.0 (116) |
| Age 40–59 years | 46.6 (265) | 49.0 (372) |
| Age ≥60 years | 32.8 (189) | 35.0 (277) |
| Women | 58.2 (346) | 67.4 (508) |
| Urban residence | 35.1 (269) | 38.4 (385) |
| Education: none | 27.9 (152) | 31.5 (231) |
| Education: primary | 28.4 (165) | 24.9 (194) |
| Education: secondary | 30.3 (170) | 24.5 (197) |
| Education: higher | 13.4 (89) | 19.1 (143) |
| Wealth: poorest | 8.6 (47) | 8.4 (59) |
| Wealth: poorer | 9.5 (50) | 12.8 (88) |
| Wealth: middle | 16.4 (87) | 15.7 (114) |
| Wealth: richer | 21.4 (126) | 23.5 (173) |
| Wealth: richest | 44.2 (266) | 39.6 (331) |
| BMI <18.5 kg/m<sup>2</sup> | 5.9 (30) | 4.6 (33) |
| BMI 18.5–22.9 kg/m<sup>2</sup> | 27.2 (149) | 21.7 (159) |
| BMI 23.0–27.4 kg/m<sup>2</sup> | 43.8 (239) | 42.4 (326) |
| BMI ≥27.5 kg/m<sup>2</sup> | 23.1 (139) | 31.3 (228) |

Note: Values are survey-weighted percentages with unweighted counts in parentheses. BMI percentages are based on participants with valid BMI (557 in 2017–18 and 746 in 2022). BMI was missing for 19 participants in each survey.

We fitted separate survey-weighted modified Poisson models for awareness of both conditions and medication use for both conditions in the pooled sample [20]. Both models adjusted for survey round, sex, age group, residence, education, wealth quintile, BMI category and division, with missing BMI included as a separate category. We did not fit an adjusted model for joint control because few participants met both targets. Among adults taking medication for both conditions, we fitted separate survey-weighted modified Poisson models for BP control (systolic BP <140 mmHg and diastolic BP <90 mmHg) and glycaemic control (fasting plasma glucose <7.0 mmol/L), adjusted for survey round, sex, age group and urban or rural residence. We report adjusted prevalence ratios (aPRs) with design-based 95% confidence intervals.

We estimated Erreygers-corrected concentration indices [21] for coexisting hypertension and diabetes in the full analytic sample and for joint awareness, treatment and control among adults with both conditions. Within each survey and analytic group, adults were ranked by the household wealth index factor score using survey-weighted fractional ranks. Participants with tied scores were assigned the same weighted midrank. Positive indices indicated concentration among wealthier adults. To show the wealth gradient directly, we also estimated joint awareness and treatment by household wealth quintile. We obtained 95% percentile confidence intervals from 2,000 bootstrap replicates that resampled primary sampling units with replacement within strata and recalculated wealth ranks in each replicate. We estimated between-survey change as the 2022 index minus the 2017–18 index and used independently resampled survey rounds to obtain confidence intervals for the differences. Analyses were done in R version 4.5.2 (R Foundation for Statistical Computing, Vienna, Austria), using the haven (2.5.5) package to import the data, tidyselect (1.2.1) for data handling and the survey (4.4-8) package for design-based estimation. The estimates were cross-checked against an independent implementation in Python 3.13 (pandas 3.0.5, NumPy 2.5.3, SciPy 1.18.1). The R script and the Python code are provided in S1 Code. Single-condition hypertension estimates matched published BDHS 2022 values within 1 percentage point. Two-sided p-values <0.05 were considered statistically significant, with no correction for multiple comparisons. No sample size calculation was done: all eligible adults in both surveys were included. Full regression results are in S2 Table.

### Ethics

This study analysed publicly available, de-identified BDHS data. The survey protocols were approved by the ICF Institutional Review Board and the National Research Ethics Committee of the Bangladesh Medical Research Council (BMRC). Informed consent was verbal: interviewers read a standard consent statement aloud, recorded the respondent’s agreement and signed the questionnaire. Consent was obtained before the interview and again before each blood pressure reading and the blood glucose test. The DHS Program authorised data use for this project on 9 December 2026, and the authors accessed the datasets for this research on 10 December 2026. The data files contain no names, addresses or other information that could identify individual participants, and the authors had no access to such information during or after data collection. No further ethical approval was required.

### Use of artificial intelligence tools

Claude Opus 5.5 (Anthropic), a large language model assistant, was used to search the literature for related studies, write the Python code for data preparation and survey-weighted analysis, run the analyses, draw the figures, and draft and format the manuscript text. The authors checked the AI-assisted work in three ways: the single-condition estimates were compared with published BDHS figures; the full analysis was independently re-run by the second author in R; and the authors reviewed and edited all text, verified every reference against its source, and confirmed that each number in the text matches the analysis output. All analysis code is provided in S1 Code. The authors take full responsibility for the content of this article.

## Results

### Sample and prevalence

Of 14,706 eligible adults in 2017–18 and 15,272 in 2022, 11,990 and 13,254 were analysed (Fig 1). Hypertension prevalence was 28.1% (95% CI 27.1–29.1) in 2017–18 and 20.9% (20.0–21.9) in 2022. Diabetes prevalence was 10.1% (9.4–10.9) and 16.5% (15.5–17.4). Coexisting hypertension and diabetes rose from 4.7% (4.2–5.2) to 5.5% (5.1–6.0), a change of 0.9 percentage points (pp; 0.2–1.5; p = 0.012). This gave 576 and 765 adults with both conditions.

In both surveys, most adults with coexisting hypertension and diabetes were aged 40 years or older and belonged to the two highest household wealth quintiles (Table 1). Women accounted for 58.2% of this group in 2017–18 and 67.4% in 2022. Among participants with valid BMI, 23.1% in 2017–18 and 31.3% in 2022 had BMI ≥27.5 kg/m².

### Joint care cascade

The largest difference between adjacent cascade steps was between awareness of at least one condition and awareness of both (Table 2, Fig 2). In 2022, 77.2% of adults with both conditions reported a prior diagnosis of at least one condition, and 37.3% reported prior diagnoses of both. The proportion taking medication for both conditions was 32.3% in 2017–18 and 31.1% in 2022. Joint control was 4.2% (95% CI 2.7–6.2) in 2017–18 and 2.9% (95% CI 1.7–4.8) in 2022. The estimated change was −1.2 percentage points (95% CI −3.5 to 1.0, p = 0.29). At the stricter BP threshold of <130/80 mmHg, joint control was 1.0% and 1.3%, respectively.

**Fig 2.**
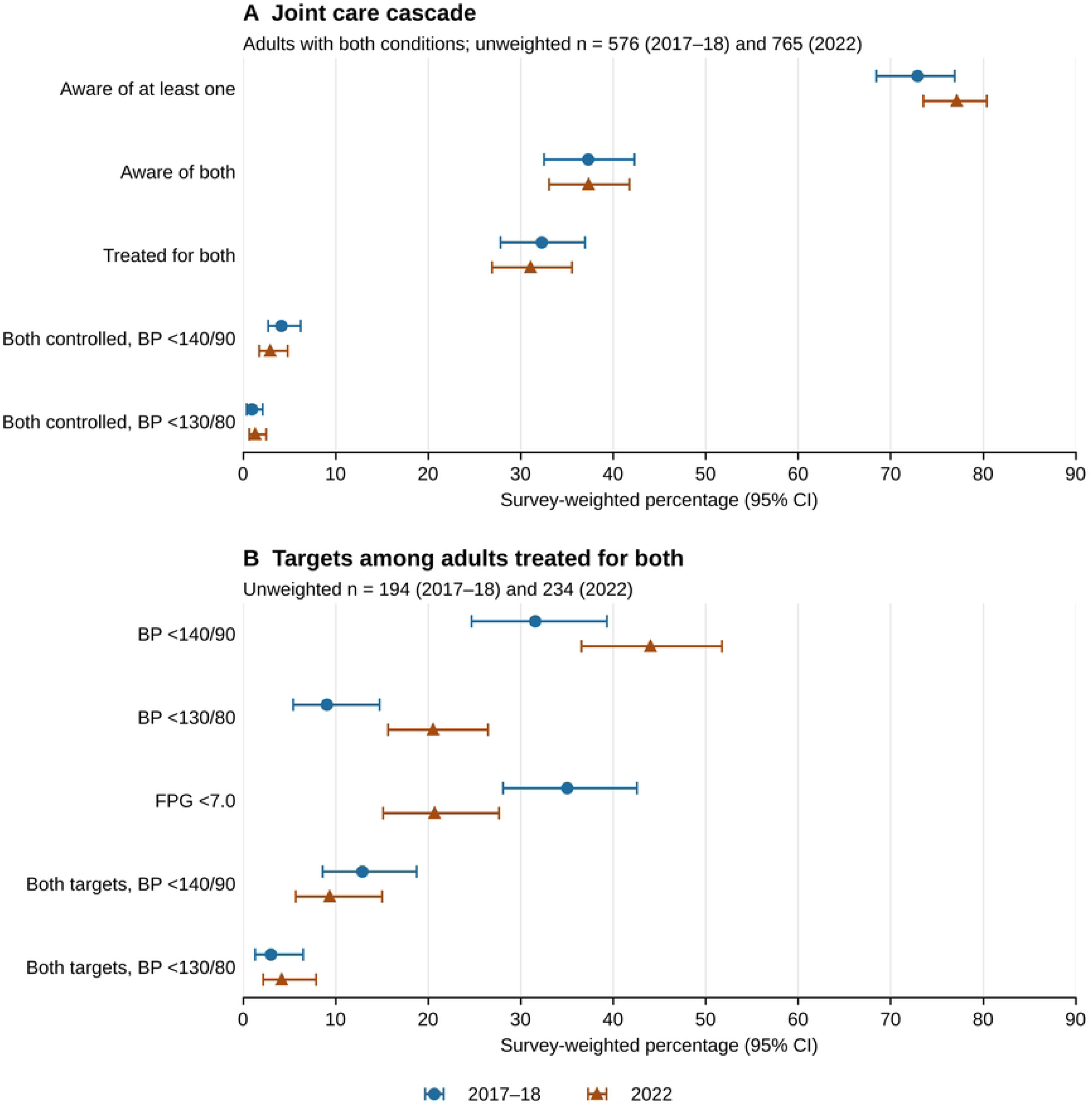
Joint care cascade and attainment of blood pressure and glucose targets in Bangladesh, 2017–18 and 2022. (A) Awareness, treatment and joint control among adults with coexisting hypertension and diabetes (unweighted n = 576 in 2017–18 and 765 in 2022). Joint control required medication use for both conditions, BP below the indicated threshold and FPG <7.0 mmol/L. (B) Attainment of the BP and FPG targets separately and jointly among adults taking medication for both conditions (unweighted n = 194 in 2017–18 and 234 in 2022). Points show survey-weighted percentages and horizontal bars show 95% confidence intervals. BP, blood pressure. FPG, fasting plasma glucose.

**Table 2.** Joint care cascade among adults with coexisting hypertension and diabetes (weighted %, 95% CI).

| Step | 2017–18 (n = 576) | 2022 (n = 765) | Change, pp (95% CI) | p |
|---|---|---|---|---|
| Aware of at least one condition | 72.9 (68.5–76.9) | 77.2 (73.5–80.4) | 4.2 (−1.2 to 9.7) | 0.13 |
| Aware of both | 37.3 (32.6–42.3) | 37.3 (33.1–41.8) | 0.0 (−6.5 to 6.6) | 0.99 |
| Treated for both | 32.3 (27.9–37.0) | 31.1 (26.9–35.6) | −1.2 (−7.5 to 5.1) | 0.72 |
| Both controlled, BP <140/90 mmHg | 4.2 (2.7–6.2) | 2.9 (1.7–4.8) | −1.2 (−3.5 to 1.0) | 0.29 |
| Both controlled, BP <130/80 mmHg | 1.0 (0.4–2.1) | 1.3 (0.7–2.5) | 0.3 (−0.8 to 1.5) | 0.56 |

All rows use adults with coexisting hypertension and diabetes as the denominator. Percentages are survey-weighted, and sample sizes are unweighted. Joint control required current medication use for both conditions, systolic and diastolic blood pressure below their respective thresholds, and fasting plasma glucose <7.0 mmol/L. Changes are reported in percentage points and calculated as the 2022 estimate minus the 2017–18 estimate.

### Targets among treated adults

Among adults taking medication for both conditions, 44.1% had blood pressure <140/90 mmHg in 2022 compared with 31.6% in 2017–18, a difference of 12.5 percentage points (95% CI 1.8 to 23.1) (Table 3). The proportion with blood pressure <130/80 mmHg was also higher in 2022 (20.6% versus 9.0%; difference 11.5 percentage points, 95% CI 4.5 to 18.6). The proportion with fasting plasma glucose <7.0 mmol/L was lower in 2022 (20.7% versus 35.0%; difference −14.3 percentage points, 95% CI −23.9 to −4.7). In adjusted models, BP control was more prevalent in 2022 than in 2017–18 (aPR 1.332, 95% CI 1.004–1.767), while glycaemic control was less prevalent (aPR 0.602, 95% CI 0.420–0.864). BP control was more prevalent among urban than rural residents (aPR 1.544, 95% CI 1.177–2.027) (S2 Table).

**Table 3.** Blood pressure and fasting plasma glucose targets among adults taking medication for both hypertension and diabetes, Bangladesh, 2017–18 and 2022.

| Target | 2017–18 (n = 194) | 2022 (n = 234) | Change, pp (95% CI) | p |
|---|---|---|---|---|
| BP <140/90 mmHg | 31.6 (24.7–39.4) | 44.1 (36.6–51.8) | 12.5 (1.8 to 23.1) | 0.021 |
| BP <130/80 mmHg | 9.0 (5.4–14.8) | 20.6 (15.7–26.5) | 11.5 (4.5 to 18.6) | 0.001 |
| FPG <7.0 mmol/L | 35.0 (28.1–42.6) | 20.7 (15.1–27.7) | −14.3 (−23.9 to −4.7) | 0.004 |
| Both, BP <140/90 mmHg | 12.9 (8.6–18.8) | 9.4 (5.7–15.1) | −3.5 (−10.3 to 3.3) | 0.32 |
| Both, BP <130/80 mmHg | 3.0 (1.3–6.5) | 4.2 (2.2–7.9) | 1.2 (−2.4 to 4.8) | 0.51 |

Note: Percentages are survey-weighted, and column sample sizes are unweighted. Each row uses adults taking medication for both conditions as the denominator. The blood pressure criterion requires both systolic and diastolic measurements to be below the stated thresholds. Changes are expressed in percentage points and calculated as the 2022 estimate minus the 2017–18 estimate. FPG, fasting plasma glucose.

### Socioeconomic inequality and associated factors

Coexisting hypertension and diabetes was concentrated among wealthier adults in both surveys, with Erreygers indices of 0.065 in 2017–18 and 0.066 in 2022 (Table 5). Among adults with both conditions, the index for joint awareness increased from 0.105 to 0.267 (change 0.162, 95% CI 0.029 to 0.294), and the index for joint treatment increased from 0.112 to 0.258 (change 0.146, 95% CI 0.022 to 0.267). For joint control, the confidence intervals for both survey-specific indices and their difference included zero. The gradient was clearest at the top of the wealth distribution (Fig 3). In 2022, 50.7% of adults with both conditions in the richest quintile were aware of both, compared with 19.4% in the poorest quintile; for treatment of both, the figures were 43.5% and 16.3%.

**Fig 3.**
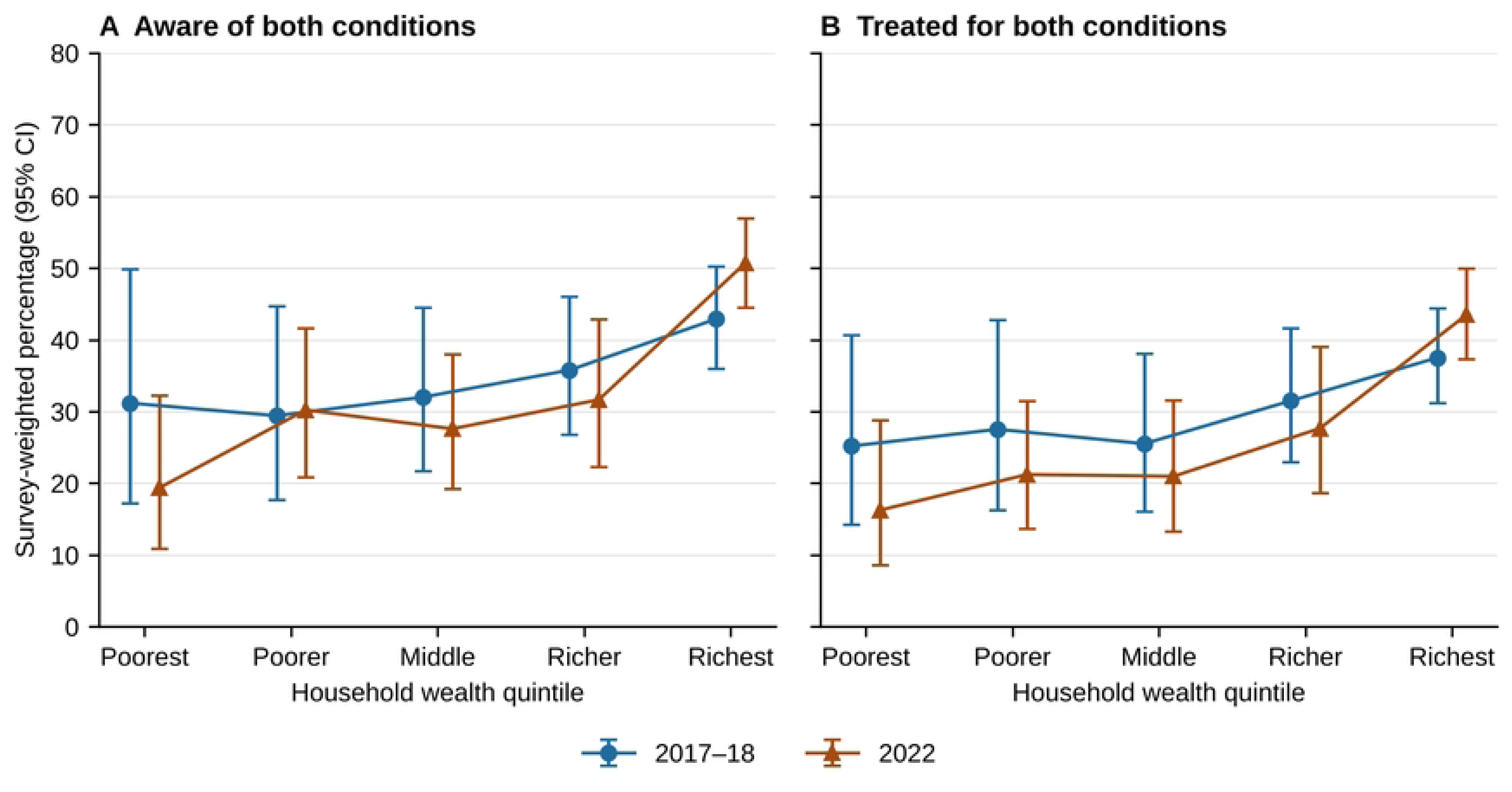
Awareness and treatment of both conditions by household wealth quintile among adults with coexisting hypertension and diabetes, Bangladesh, 2017–18 and 2022. (A) Aware of both conditions. (B) Treated for both conditions. Points show survey-weighted percentages and vertical bars show 95% confidence intervals. Unweighted numbers per quintile ranged from 47 to 331.

In adjusted models, joint awareness and treatment were more prevalent among women, adults aged 40 years or older, adults with higher education and adults in the richest wealth quintile than in their respective reference groups (Table 4, Fig 4). The estimates provided little evidence of associations with survey round, residence, BMI category or division.

**Fig 4.**
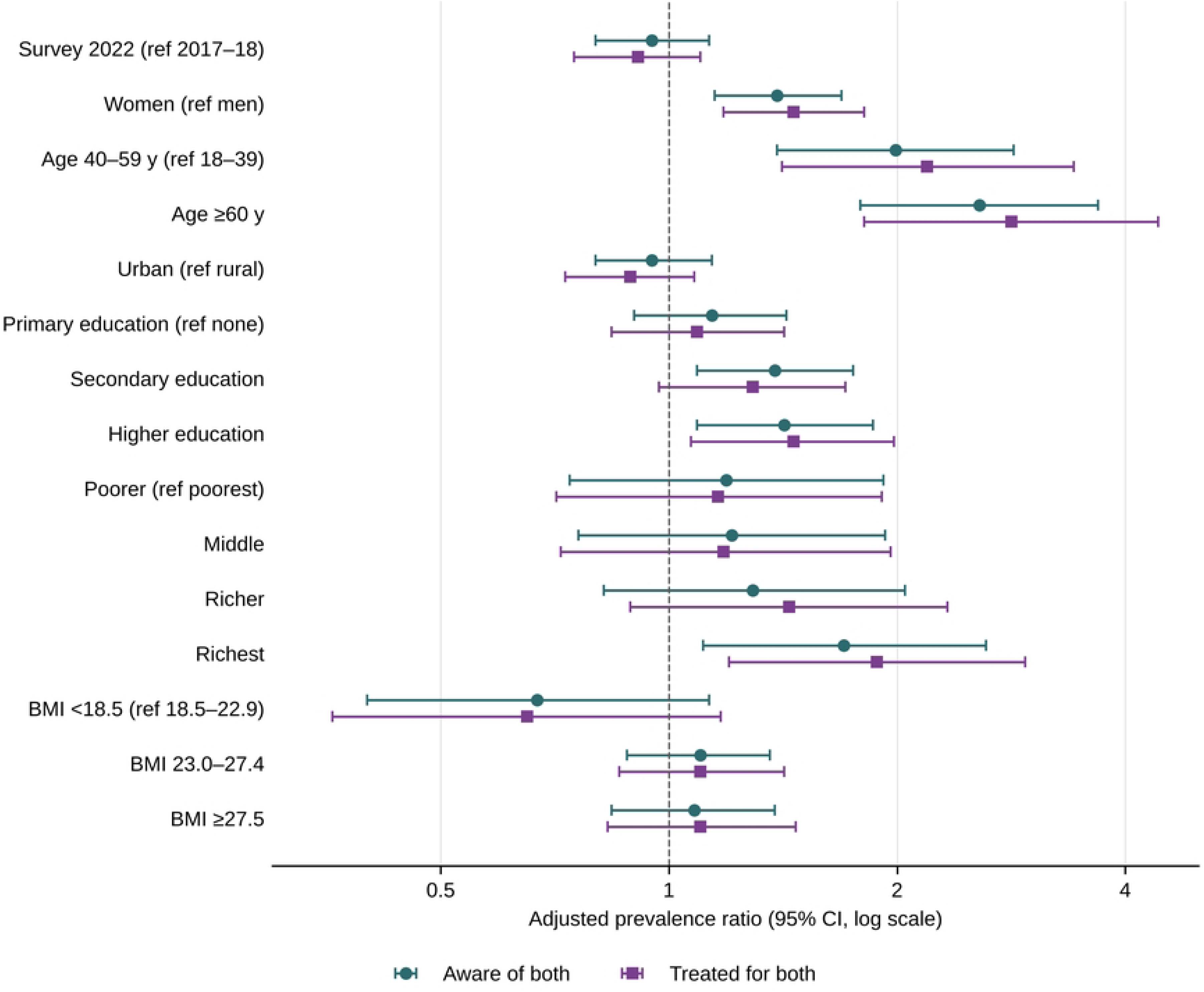
Factors associated with awareness and treatment of both conditions among adults with coexisting hypertension and diabetes (pooled, n = 1,341). Points show adjusted prevalence ratios and horizontal bars show 95% confidence intervals from survey-weighted modified Poisson models adjusted for all factors shown and for division, with missing BMI as a separate category. The dashed line marks a prevalence ratio of 1. The x-axis is on a log scale. BMI, body mass index (kg/m²).

**Table 4.** Factors associated with awareness and treatment of both conditions among adults with coexisting hypertension and diabetes (pooled, n = 1,341).

| Factor | Aware of both, aPR (95% CI) | Treated for both, aPR (95% CI) |
|---|---|---|
| Survey 2022 (ref 2017–18) | 0.95 (0.80–1.13) | 0.91 (0.75–1.10) |
| Women (ref men) | 1.39 (1.15–1.69) | 1.46 (1.18–1.81) |
| Age 40–59 years (ref 18–39) | 1.99 (1.39–2.85) | 2.19 (1.41–3.42) |
| Age ≥60 years | 2.57 (1.79–3.68) | 2.83 (1.81–4.42) |
| Urban (ref rural) | 0.95 (0.80–1.14) | 0.89 (0.73–1.08) |
| Primary education (ref none) | 1.14 (0.90–1.43) | 1.09 (0.84–1.42) |
| Secondary education | 1.38 (1.09–1.75) | 1.29 (0.97–1.71) |
| Higher education | 1.42 (1.09–1.86) | 1.46 (1.07–1.98) |
| Poorer (ref poorest) | 1.19 (0.74–1.92) | 1.16 (0.71–1.91) |
| Middle | 1.21 (0.76–1.93) | 1.18 (0.72–1.96) |
| Richer | 1.29 (0.82–2.05) | 1.44 (0.89–2.33) |
| Richest | 1.70 (1.11–2.62) | 1.88 (1.20–2.95) |
| BMI <18.5 kg/m<sup>2</sup> (ref 18.5–22.9) | 0.67 (0.40–1.13) | 0.65 (0.36–1.17) |
| BMI 23.0–27.4 kg/m<sup>2</sup> | 1.10 (0.88–1.36) | 1.10 (0.86–1.42) |
| BMI ≥27.5 kg/m<sup>2</sup> | 1.08 (0.84–1.38) | 1.10 (0.83–1.47) |

Note: aPR, adjusted prevalence ratio. CI, confidence interval. Separate survey-weighted modified Poisson models adjusted for all listed factors and division. Missing BMI was a separate category (n = 38). Full results are in S2 Table.

**Table 5.** Wealth-related inequality in coexisting hypertension and diabetes and the joint care cascade, Bangladesh, 2017–18 and 2022.

| Outcome | 2017–18, index (95% CI) | 2022, index (95% CI) | Change (95% CI) |
|---|---|---|---|
| Coexisting hypertension and diabetes | 0.065 (0.053 to 0.076) | 0.066 (0.055 to 0.078) | 0.001 (−0.015 to 0.018) |
| Awareness of both conditions | 0.105 (0.006 to 0.200) | 0.267 (0.178 to 0.355) | 0.162 (0.029 to 0.294) |
| Treatment for both conditions | 0.112 (0.020 to 0.200) | 0.258 (0.176 to 0.339) | 0.146 (0.022 to 0.267) |
| Control of both conditions (BP <140/90 mmHg) | −0.001 (−0.038 to 0.036) | 0.021 (−0.005 to 0.050) | 0.021 (−0.023 to 0.068) |

Note: Positive Erreygers indices indicate concentration among wealthier adults. Coexistence was assessed in the full analytic sample and care outcomes among adults with both conditions. Change is the 2022 index minus the 2017–18 index, calculated before rounding. CIs are based on 2,000 stratified PSU bootstrap replicates.

## Discussion

### Main findings

To our knowledge, this is the first national estimate of the joint care cascade for coexisting hypertension and diabetes in Bangladesh. Roughly one adult in eighteen had both conditions in 2022. Fewer than one in twenty of them had both controlled, with no clear change from 2017–18. We would highlight three results. The biggest drop in the cascade came at diagnosis of the second condition: most adults knew about one condition, but only about a third knew about both. Among treated patients, BP control improved while glycaemic control deteriorated. And pro-rich inequality in awareness and treatment of both conditions increased.

### The missed second diagnosis

Around 36% of adults with both conditions in 2017–18, and 40% in 2022, had been told about only one of them. These people were already in contact with health services, so there was a chance to check for the other condition, but it was missed. This points to care organised around single diseases. BP is measured when a patient comes for hypertension and glucose when the patient comes for diabetes, but often not both. Bangladesh’s NCD corners and community clinics, which follow the WHO PEN approach, are meant to screen for both [15]. Our findings suggest that checking glucose in every patient with hypertension, and BP in every patient with diabetes, has not yet become routine. Since these patients already attend services, this may be one of the easier gaps to close.

### Opposite trends in BP and glucose control

The rise in BP control among treated patients, with the share reaching <130/80 mmHg more than doubling, fits national reports of better hypertension control between the two surveys [2,22]. Better access to antihypertensive medicines through community clinics may have helped. Glycaemic control, in contrast, declined. Among adults treated for both conditions, the proportion with FPG <7.0 mmol/L fell from 35% to 21%, and this held after adjustment. Low and falling glycaemic control has also been reported among people with diabetes in general in 2022 [4]. Several factors could explain this: more obesity (adults with both conditions and BMI ≥27.5 kg/m² rose from 23% to 31%), interrupted follow-up and medicine supply during the COVID-19 pandemic, continued reliance on oral agents without timely intensification [23], and poor access to insulin in primary care, where a nationwide facility survey found injectable insulin in fewer than 5% of upazila health complexes [24]. Differences in measurement or in fasting between the surveys may also play a part. Clinical practice probably adds to the problem. Glucose-lowering treatment is often not stepped up when targets are missed [23], and patients and doctors alike can be reluctant to start insulin [25], partly because of negative beliefs about it [26]. Either would keep treated patients above the glucose target. Antihypertensive treatment, on the other hand, is usually one or two tablets a day, and simpler, less frequent dosing goes with better adherence [27]. This may be part of the reason BP control improved when glucose control did not. Monitoring matters as well. When follow-up relies on a single fasting or random glucose reading, patients who keep more closely to their diet and medicines in the days before a visit can look better controlled than they are [28]. HbA1c, which reflects average glucose over about three months [29], is less open to this. At the policy level, Bangladesh’s NCD policies have been criticised for weak planning, implementation and monitoring [30]. Joint control needs both targets to be met, so better BP control on its own could not lift it, and the change in joint target attainment among treated adults was imprecisely estimated.

### Widening inequality

Having both conditions was more common among wealthier adults in both surveys. What changed was the distribution of care. Between 2017–18 and 2022, awareness and treatment of both conditions became more concentrated among the better off. As these are cross-sectional estimates, they describe a shift in who was aware and treated, not the reasons for it. Joint control was too rare for its concentration index to be estimated precisely. After adjustment, women and older adults were more likely to be aware of and treated for both conditions.

### Comparison with other studies

Separate BDHS 2022 cascades report hypertension control of about 20% [2] and diabetes control below 10% [4]. Joint control has to be lower than either, and our figure of 3% reflects the cumulative effect of the two gaps in the same patient. A national study in India found wide variation in awareness, treatment and control of both conditions [14], and the Faridpur study reported large gaps at every step of separate cascades [13]. We add a national comparison across two surveys and the diabetes-specific BP target.

### Strengths and limitations

The study has several strengths: two nationally representative surveys with measured BP and fasting glucose, a design-based analysis, inequality measured at each step, and a clinically relevant BP target for diabetes. It also has limitations. First, diagnosis relied on BP readings from one visit and a single fasting glucose test, which may misclassify some adults, and diabetes was not confirmed by HbA1c. Second, awareness and treatment were self-reported and open to recall and social desirability bias. The surveys recorded only whether medicine was taken, not the drug class, dose, adherence or insulin use. Third, hypertension prevalence fell and diabetes prevalence rose sharply between the surveys. Part of this may reflect differences in protocol or fasting compliance and a change of BP monitor model (UA-767 Plus to UA-767F/FAC); the pooled models adjust for survey year but cannot remove measurement differences. Fourth, the household sampling weights do not correct for individual non-participation in biomarker measurement. Women made up a larger share of adults with both conditions in 2022 than in 2017–18, which may partly reflect lower participation of men, and adults who had not fasted for at least 8 hours (0.2% of those with valid glucose in 2017–18 and 3.1% in 2022) were excluded. Fifth, few adults had both conditions controlled, so CIs are wide and joint control could not be modelled. Finally, because the design is cross-sectional, the associations we report are not causal.

## Conclusion

Fewer than one in twenty Bangladeshi adults with coexisting hypertension and diabetes have both conditions under control, and there is no clear sign that this improved between 2017–18 and 2022. The main problems are a second diagnosis that is missed in patients already in care, worsening glucose control in treated patients, and growing inequality in access. Testing for both conditions at every NCD contact, stepping up glucose-lowering treatment in primary care and protecting patients from the cost of long-term medicines could help close these gaps. Programmes should track joint control, and not only the control of each disease.

## Data Availability

The data are third-party data from the Demographic and Health Surveys (DHS) Program and cannot be shared by the authors under the DHS terms of use. Any researcher can obtain the Bangladesh DHS 2017–18 and 2022 datasets free of charge by registering at https://dhsprogram.com/data/. The authors had no special access privileges.

## Acknowledgments

We thank the DHS Program and the National Institute of Population Research and Training (NIPORT) for access to the data, and the survey participants.

## Supporting information

**S1 Table. Sequential selection of the analytic sample by survey round.** Unweighted counts remaining after each selection stage (adults in biomarker households; after excluding pregnant participants; with valid blood pressure; with valid glucose; with recorded fasting ≥8 hours).

**S2 Table. Full survey-weighted modified Poisson regression results.** (A) Awareness and treatment among adults with coexisting hypertension and diabetes (n = 1,341). (B) BP and glycaemic control among adults taking medication for both conditions (n = 428).

**S1 Checklist. STROBE checklist.**

**S1 Code. Analysis code.** R script for the main analysis, and Python scripts used to cross-check the estimates and draw the figures.

